# *PPP2R5D*-related parkinsonism: results from a large global multi-ancestry analysis

**DOI:** 10.64898/2026.12.08.26368981

**Authors:** Ignacio J. Keller Sarmiento, Roberta Bovenzi, Guillaume Cogan, Valentina Quintana Peña, Allison Dilliott, Roy N. Alcalay, Azlina Ahmad-Annuar, Alexander Balck, Peter Bauer, Christian Beetz, Gulcin Benbir Senel, Traki Benhassine, Miguel Martín Bórnez, Maria Bozi, Bernabe I. Bustos, Agata Gajos, Kamalini Ghosh Galvelis, María del Pilar Gómez Garre, Aysegul Gunduz, Steven Gunzler, Peter Heutink, Walaa A. Kamel, Han-Joon Kim, Teresa Kleinz, Erika Lam, Lara M. Lange, Shen-Yang Lim, Natalia López González del Rey, Sarah Meftahi, Aurélie Méneret, Pablo Mir, Henry Moore, Huw R. Morris, Laura Muñoz Delgado, Martha Nance, Njideka Okubadejo, Hicham El Otmani, Nikolaos Papagiannakis, Mandy Radefeldt, Jessika Rider, Miriam Sklerov, Ai Huey Tan, Yi Wen Tay, Christelle Tesson, Claudia M. Testa, Bayasgalan Tserensodnom, Khosbayar Tulgaa, Francesc Valldeoriola, Cornelis Blauwendraat, Andrew B. Singleton, Christine Klein, Joanne Trinh, Alexis Brice, Niccolò E. Mencacci, the Global Parkinson’s Genetics Program (GP2)

**Affiliations:** Ken and Ruth Davee Department of Neurology and Simpson Querrey Center for Neurogenetics, Northwestern University Feinberg School of Medicine, Chicago, IL, USA; Azienda USL Toscana Nord Ovest, Piombino, Livorno, Italy; Sorbonne Université, Institut du Cerveau - Paris Brain Institute - ICM, Institut National de la Recherche Médicale-U1127, Centre National de la Recherche Scientifique-UMR7225, APHP, Paris, France; Hospital Universitario Evaristo García - Universidad del Valle, Cali, Colombia; Montreal Neurological Institute-Hospital, McGill University, Montréal, QC, Canada; Movement Disorders Unit, Neurological Institute, Tel Aviv Medical Center, Tel Aviv, Israel and Department of Neurology, Columbia University Irving Medical Center, New York, NY; Department of Biomedical Science, Faculty of Medicine, Universiti Malaya, Kuala Lumpur, Malaysia; Institute of Neurogenetics, University of Luebeck, Luebeck, Germany; Section for Movement Disorders, Department of Neurology, University of Luebeck and University Hospital Schleswig-Holstein Campus Luebeck, Luebeck, Germany; CENTOGENE GmbH, Rostock, Germany; Istanbul University-Cerrahpasa, Cerrahpasa Faculty of Medicine, Department of Neurology, Istanbul, Turkiye; Biologie Cellulaire et Moléculaire, Faculté des Sciences Biologiques, Université des Sciences et de la Technologie Houari Boumediene, Alger, Algeria; Unidad de Trastornos del Movimiento, Servicio de Neurología, Instituto de Biomedicina de Sevilla, IBiS/Hospital Universitario Virgen del Rocío/Universidad de Sevilla, Sevilla, Spain; Centro de Investigación Biomédica en Red sobre Enfermedades Neurodegenerativas (CIBERNED), Instituto de Salud Carlos III, Madrid, Spain; 2nd Department of Neurology, General Hospital of Athens “Elpis”, Athens, Greece; Department of Extrapyramidal Diseases, Medical University of Lodz, Lodz, Poland; Clinical Research, Parkinson’s Foundation, New York, NY 10018, USA; University Hospitals Cleveland Medical Center and Case Western Reserve University School of Medicine, Cleveland, OH, USA; Neurology Department, Faculty of Medicine, Beni-Suef University, Egypt; Neurogenetic specialist, Kuwait Medical Genetics Center, Kuwait; Department of Neurology and Movement Disorder Center, Seoul National University College of Medicine, Seoul National University Hospital, Seoul 03080, Korea; Department of Clinical and Movement Neurosciences, UCL Queen Square Institute of Neurology, London, United Kingdom; Department of Neurology, University Medical Center Hamburg-Eppendorf, Hamburg, Germany; Division of Neurology, Department of Medicine, Faculty of Medicine, Universiti Malaya, Kuala Lumpur, Malaysia; Global Parkinson’s Genetics Program (GP2), Chevy Chase, MD, USA; Faculty of Biological Sciences, University of Sciences and Technology, Algiers, Algeria; Sorbonne Université, Institut du Cerveau – Paris Brain Institute – ICM, Inserm, CNRS, Assistance Publique Hôpitaux de Paris, Department of Neurology, DMU Neurosciences, Hôpital Pitié-Salpêtrière, Paris, France; Departamento de Medicina, Facultad de Medicina, Universidad de Sevilla, Sevilla, Spain; Parkinson’s Disease and Movement Disorders Division, Department of Neurology, University of Miami Miller School of Medicine, Miami, FL, USA; Park Nicollet Struthers Parkinson’s Center, Golden Valley, MN, USA; Department of Neurology, University of Minnesota, Minneapolis, MN, USA; College of Medicine, University of Lagos, Lagos State, Nigeria; Department of Neurology, IBN ROCHD University Hospital, Casablanca, Morocco; First Neurology Department, Medical School, National and Kapodistrian University of Athens, Athens, Greece; Department of Neurology, University of North Carolina at Chapel Hill, Chapel Hill, NC, USA; Department of Neurology, School of Medicine, Mongolian National University of Medical Sciences, Ulaanbaatar, Mongolia; Department of Clinical Laboratory, School of Medicine, Mongolian National University of Medical Sciences, Ulaanbaatar, Mongolia; Movement Disorders Unit, Institut de Neurociències, Hospital Clínic de Barcelona, Universitat de Barcelona, Barcelona, Spain; Coalition for Aligning Science, Chevy Chase, MD, USA; The Neurogenetics Coalition, Gaithersburg, MD, USA

## Abstract

**Background:** Pathogenic variants in *PPP2R5D* are known to cause Jordan syndrome, a neurodevelopmental disorder featuring intellectual disability, autism spectrum disorder, and epilepsy. Parkinsonism has been described in a small number of individuals.

**Objective:** We report the identification of *PPP2R5D* pathogenic or likely pathogenic variants in a large global Parkinson’s disease cohort and define the genetic and clinical spectrum of *PPP2R5D*-related parkinsonism.

**Methods:** We screened for exonic and splice-site *PPP2R5D* variants in 50,304 individuals with Parkinson’s Disease across 11 ancestries from the Global Parkinson’s Genetics Program, the Parkinson’s Foundation PD GENEration study, and the Paris Brain Institute cohorts, and 15,312 controls from the Global Parkinson’s Genetics Program.

**Results:** Seven pathogenic or likely pathogenic missense variants were identified in 23 unrelated individuals with parkinsonism (0.046%). Three additional missense variants of uncertain significance located within mutational hotspots and two predicted loss-of-function variants were identified in five individuals with parkinsonism and prioritized for further phenotypic characterization. Among pathogenic and likely pathogenic variant carriers, 87% (20/23) had early-onset parkinsonism (before age 50 years). Levodopa responsiveness was documented in all individuals with available data. Clinical benefit from deep-brain stimulation was reported in all three treated individuals with available outcome data. Clinical features of Jordan Syndrome were reported in 12 out of 16 individuals with available data (75%).

**Conclusions:** Our study represents a large-scale, multi-ancestry characterization of *PPP2R5D*-related parkinsonism, showing that it frequently presents as an early-onset, levodopa-responsive parkinsonism phenotype, sometimes in the absence of Jordan syndrome features. These findings support inclusion of *PPP2R5D* in the diagnostic work-up of early-onset parkinsonism.

## Introduction

Parkinson’s disease (PD) is a common neurodegenerative disorder in which genetic factors play a major role, particularly in early-onset forms. Genetic forms are estimated to account for approximately 15% of individuals with PD, and ongoing large-scale sequencing efforts are progressively expanding the number of genes implicated in PD and related parkinsonian disorders [1,2].

*PPP2R5D* (OMIM *601646) encodes the B56δ regulatory subunit of protein phosphatase 2A (PP2A), one of the major serine/threonine phosphatases in the brain, which is involved in several cellular pathways, including the regulation of proliferation, apoptosis, and dopaminergic neurotransmission [3].

*De novo* missense variants in *PPP2R5D* cause Jordan syndrome (JS, MIM #616355), a neurodevelopmental disorder characterized by global developmental delay, autism spectrum disorder, dysmorphic features, speech impairment, and seizures. A small number of individuals carrying pathogenic *PPP2R5D* variants have also been reported to develop early-onset levodopa-responsive parkinsonism, suggesting a link between *PPP2R5D* dysfunction and dopaminergic neurodegeneration [3–8].

However, the number of reported individuals remains limited, and the clinical and genetic spectrum of *PPP2R5D*-associated parkinsonism has not yet been systematically defined in large PD cohorts. Therefore, whether *PPP2R5D* represents a rare cause of isolated parkinsonism, a contributor to PD risk, or a syndromic disorder combining neurodevelopmental and neurodegenerative manifestations remains unclear.

By leveraging data from more than 50,000 PD cases and over 15,000 controls from multiple internationally recruited cohorts, this study represents a large-scale multi-ancestry assessment of *PPP2R5D* in PD.

## Methods

### Cohorts

We extracted exonic and splice-site variants in *PPP2R5D* across three PD genetic datasets and one control cohort. The studied population included (i) 33,242 PD cases and 15,312 unaffected controls from the Global Parkinson’s Genetics Program (GP2) Whole Genome Sequencing dataset, Release 12 (GP2 R12, DOI: 10.5281/zenodo.20932193); (ii) 14,648 PD cases from the Parkinson’s Foundation PD GENEration study clinical exome sequencing cohort [2,9], and (iii) 2,414 additional PD cases from the Paris Brain Institute (whole-exome sequencing), reported elsewhere [10,11]. Overall, the analysis comprised 50,304 PD cases and 15,312 controls. All participants provided written informed consent under protocols approved by their respective research ethics boards. Participant and clinical study identifiers were cross-referenced across GP2, PD GENEration, and the Paris Brain Institute cohorts prior to analysis, removing any overlapping records. Within the GP2 cohort, relatedness filtering was performed using GenoTools to ensure all included cases and controls were unrelated. Furthermore, cross-referencing of clinical and genetic records confirmed that none of the 28 variant carriers overlapped with the previously published cases of PPP2R5D-associated parkinsonism.

### Genetic workflow

Data processing, quality control, and genetic ancestry inference were performed using GenoTools, as previously described [12].

*PPP2R5D* (chr6:42984570-43012342, RefGene NM_006245, hg38) exonic and splice-site variants were extracted from each cohort and subsequently classified according to the American College of Medical Genetics and Genomics/Association for Molecular Pathology (ACMG/AMP) guidelines [13] using the Franklin (https://franklin.genoox.com/clinical-db/home) tool. Variants from the GP2 and PD GENEration datasets were annotated using ANNOVAR (https://annovar.openbioinformatics.org/en/latest/) through the Verily platform (https://workbench.verily.com).

Variants initially classified as pathogenic or likely pathogenic (P/LP) for Jordan syndrome (PPP2R5D-related neurodevelopmental disorder) were retained for the primary analysis. In addition, missense variants of uncertain significance (VUS) were prioritized for further characterization when they localized within one of the three highly conserved protein regions in which known pathogenic PPP2R5D variants cluster: the acidic loop facing the C subunit (amino acid residues 193-211), the region facing the C subunit (residues 246-256), and the downstream helix (residues 415-427) [14]. Hotspot VUS identified in individuals presenting with Jordan syndrome-associated neurodevelopmental features that fulfilled ACMG/AMP criterion PP4 were subsequently reclassified as likely pathogenic.

Finally, predicted loss-of-function (LoF) variants including frameshift, nonsense, and canonical splice-site variants were retained as a distinct variant category. Although *PPP2R5D*-related neurodevelopmental disorders are primarily driven by missense variants rather than established LoF mechanisms, *PPP2R5D* exhibits a probability of LoF intolerance (pLI) of 1.00 and a LoF observed / expected upper bound fraction (LOEUF) of 0.246, suggesting that LoF allele depletion is strong in the general population and that haploinsufficiency or truncation could carry deleterious clinical consequences.

### Clinical data collection

Clinical data for individuals carrying P/LP, high-priority VUS, and LoF variants were collected through a dedicated online electronic case report form (eCRF) developed for this study. The eCRF included structured fields on demographic characteristics, *PPP2R5D* variant status, JS features, parkinsonian motor manifestations, levodopa responsiveness, motor complications, history and details of deep brain stimulation (DBS) surgery, and selected non-motor symptoms.

### Literature review

Previously reported cases with *PPP2R5D*-associated parkinsonism were collected from the available literature and descriptively summarized for comparison with the present cohort. The literature search was performed using the terms “*PPP2R5D*” AND (“parkinsonism” OR “Parkinson’s disease” OR “PD”). Case reports and case series reporting genetically confirmed individuals with *PPP2R5D* P/LP variants and a description of parkinsonism were included.

### Sequence Kernel Association Test -Optimal (SKAT-O)

Gene-based SKAT-O analyses were performed in an ancestry-stratified manner using RVTESTS (https://zhanxw.github.io/rvtests/). We evaluated three variant masks: (i) ultra-rare damaging exonic and splice-altering variants with a Genome Aggregation Database v4.1.1 (gnomAD) MAF < 0.0001 (https://gnomad.broadinstitute.org/) and a Combined Annotation Dependent Depletion (CADD) score > 20 (https://cadd.bihealth.org/), (ii) ultra-rare missense variants within established mutational hotspot regions, and (iii) P/LP variants. Analyses compared PD cases and controls from the GP2 cohort, with age, sex, and 10 ancestry-specific principal components included as covariates. Multiple-testing correction across the three variant masks tested within each ancestry was performed using the Bonferroni method (Bonferroni-adjusted p < 0.05, corresponding to a nominal significance threshold of = 0.0167). The three largest GP2 ancestries in this analysis (European, African, and East Asian) were selected for ancestry-stratified SKAT-O and enrichment analyses.

### Fisher’s Exact Test

To complement the internal case-control SKAT-O and increase statistical power by using larger reference populations, exploratory ancestry-stratified enrichment analyses were performed using Fisher’s exact test. PD cases from GP2 were compared with ancestry-matched populations from gnomAD. Analyses were conducted separately in European, East Asian, and African ancestry groups using the same variant masks and correction as in the SKAT-O analyses. Because these comparisons relied on an external reference population and did not adjust for covariates, the analyses were considered exploratory.

### Clinical data

Clinical data were analyzed descriptively across the entire group of variant carriers. Continuous variables are reported as median (interquartile range [IQR] and range), whereas categorical variables are summarized as counts and percentages with exact 95% confidence intervals where applicable. For features with missing or unavailable data, prevalence was additionally calculated among individuals with available data for each specific variable. Group comparisons of age at onset between carriers with and without intellectual disability were performed using the two-sided Mann–Whitney U test. Statistical significance was defined as two-sided p < 0.05.

## Results

### Identification of PPP2R5D variants in large Parkinson’s disease datasets

Across 50,304 PD cases from GP2, PD GENEration, and the Paris Brain Institute dataset, we identified 5 different heterozygous P/LP *PPP2R5D* variants in 20 unrelated individuals. No P/LP *PPP2R5D* variants were detected among 15,312 GP2 controls. The recurrent p.E200K variant accounted for the majority of carriers (n = 15), while the remaining individuals carried p.D251A (n = 1), p.E250Q (n = 1), p.L203P (n = 2), and p.P201S (n = 1) (**Table 1**).

In addition to pathogenic/likely pathogenic (P/LP) variants, we identified five additional high-priority variants of uncertain significance (VUS; p.E193K [n = 2], p.D195A [n = 1], p.R255Q [n = 1], p.E420Q [n = 1], and p.Y424C [n = 1]), which met our predefined prioritization criteria, namely localization within one of the three highly conserved *PPP2R5D* mutational hotspot regions in which pathogenic variants are known to cluster and are therefore considered more likely to be disease-relevant. These variants were detected in a total of six cases, with the p.E193K variant found in two unrelated cases (**Table 1**). One high-priority VUS (p.L210I) was identified in one control.

Finally, we identified two additional predicted LoF variants in the PD cohort, p.S75fs and c.1555-1G>A, each in one unrelated case; a third predicted LoF variant, c.1482-1G>T, was identified in one control (**Table 1**).

All the identified variants were absent or extremely rare in gnomAD and showed very high predicted deleteriousness scores, with CADD scores >25 [15].

Sanger sequencing was performed in two unaffected sisters of the carrier of p.E250Q and in one unaffected sister of an East Asian carrier of p.E200K, and they were found to be wild-type, consistent with segregation within the available family members. Parental or family segregation data were not available for the other variant carriers. Therefore, we could not determine whether the identified pathogenic or likely pathogenic variants arose *de novo*, as is typical for many individuals with JS, or were inherited from an affected or unaffected parent. None of the identified individuals harbored P/LP variants in other PD-related genes.

**Figure 1, panels A and B,** show the missense P/LP and high-priority VUS identified in the cohort, all of which clustered within the three conserved mutational hotspot regions [14].

**Figure 1.**
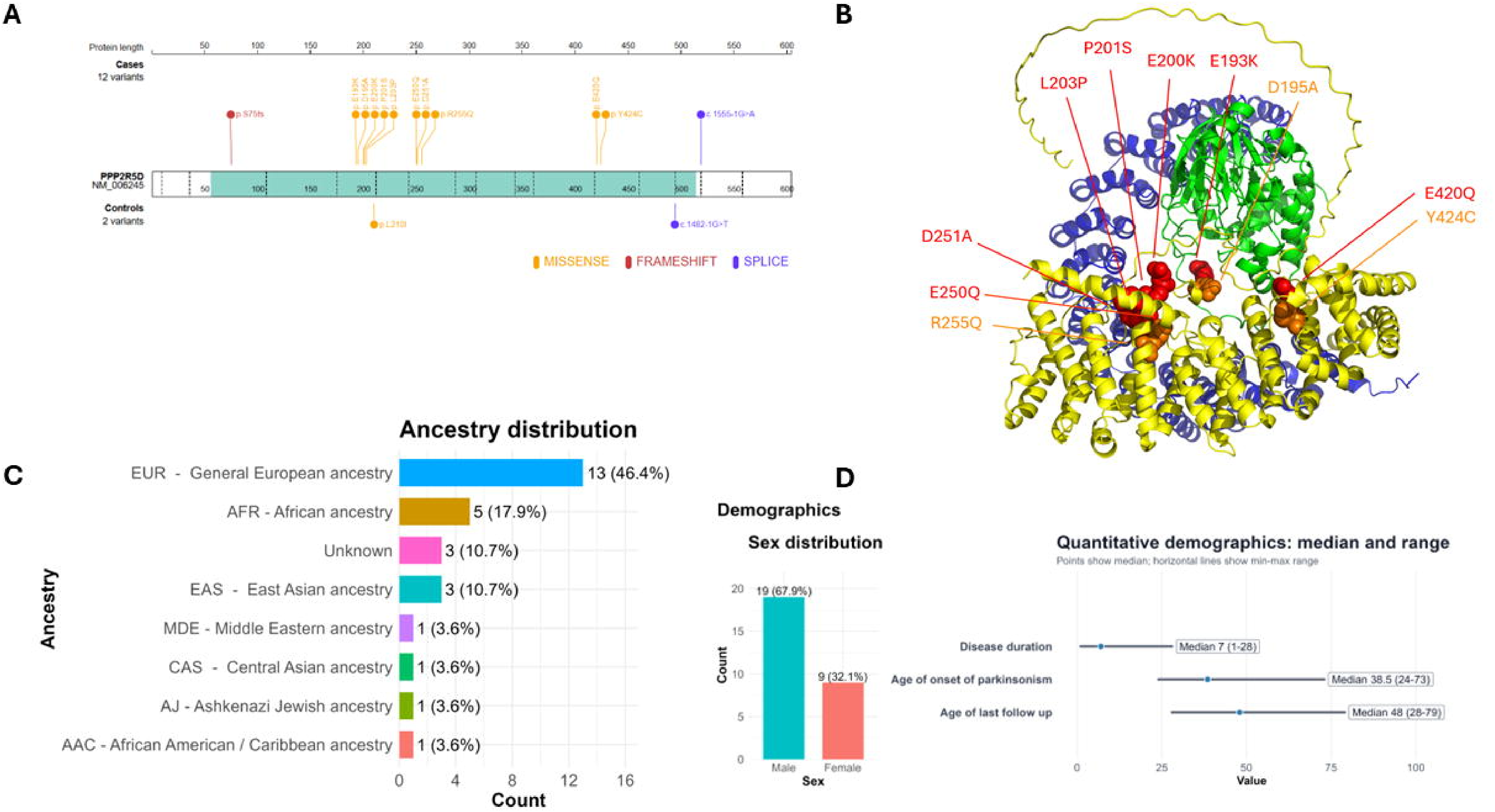
Demographic and structural distribution of *PPP2R5D* variants identified. Panel **A** shows the seven P/LP variants, the three high-priority missense VUS and two predicted LoF variants identified in PD carriers (upper track), as well as one VUS and one LoF variant identified in two controls (lower track); variants are colored according to variant class: missense variants in orange, the frameshift variant in red, and splice-site variants in purple. Figure generated using ProteinPaint [24]. **Panel B** shows the PPP2R5D protein highlighting the pathogenic and likely pathogenic (red) and high-priority missense variants (orange) identified in this cohort, all clustering within the three conserved mutational hotspot regions of PPP2R5D. Figure generated using the PyMOL Molecular Graphics System Version 3.0.0 (Schrödinger, LLC). **Panel C** shows the ancestry distribution of the variant carriers. **Panel D** represents the main demographic characteristics of the cohort.

### Clinical features of PPP2R5D P/LP variant carriers in large Parkinson’s disease datasets

Among the 20 carriers of initially classified P/LP variants, 17 (85.0%) presented with early-onset parkinsonism (age at onset <50 years; median, 37.5 years; range, 24–63 years). Neurodevelopmental features typical of JS were present in a subset of cases. Intellectual disability was reported in more than half of those with available data (9/14, 64.3%), ranging from mild to severe, including nonverbal presentation. Motor delay was reported in 5 of 12 individuals with available data (41.7%), macrocephaly in 4 of 12 (33.3%), dysmorphic features (low-set ears) in 4 of 13 (30.8%), and seizures in 1 of 12 (8.3%). Although median age at onset of parkinsonism was lower among individuals with intellectual disability than among those without intellectual disability (36.0 years [range, 28–52; n = 9] vs. 49.0 years [range, 26–63; n = 5]), this comparison was underpowered and did not reach statistical significance (Mann–Whitney U test, p = 0.35).

Among the six carriers of initially classified high-priority hotspot VUS, four had early-onset parkinsonism, with an overall median age at onset of 42.0 years (range, 30–73 years). Intellectual disability was documented in 2 of 4 individuals with available data. None of the individuals with available data exhibited motor delay (0/2), macrocephaly (0/3), dysmorphic features (0/4), or seizures (0/4). Median age at onset was 34.5 years (range, 30–39; n = 2) among those with intellectual disability compared with 52.5 years (range, 32–73; n = 2) among those without intellectual disability (underpowered comparison; Mann–Whitney U test, p = 0.67).

Given the presence of Jordan syndrome-associated neurodevelopmental features in one individual carrying p.E193K and the one carrying p.E420Q, which fulfilled ACMG/AMP criterion PP4 (patient phenotype highly specific for a disease with a single genetic etiology), these two variants were reclassified as likely pathogenic and included alongside the 20 initial P/LP carriers for the combined clinical characterization (total n = 23).

In this combined P/LP group, 20 of 23 individuals (87.0%) had early-onset parkinsonism (median age at onset, 38.0 years; range, 24–63 years). Carrier frequency was markedly higher in early-onset PD (20 of 9,744 cases; 0.205%; 95% CI, 0.125% to 0.317%) than in late-onset PD (3 of 40,560 cases; 0.0074%; 95% CI, 0.0015% to 0.0216%), corresponding to an approximately 28-fold enrichment (27.75-fold; Fisher’s exact test, odds ratio = 27.80, 95% CI, 8.24 to 146.14, p = 5.24e-12). Overall, eCRF-derived clinical data collected from the 23 individuals carrying P/LP PPP2R5D variants are summarized in Figure 2 and Supplementary Table 1.

**Figure 2.**
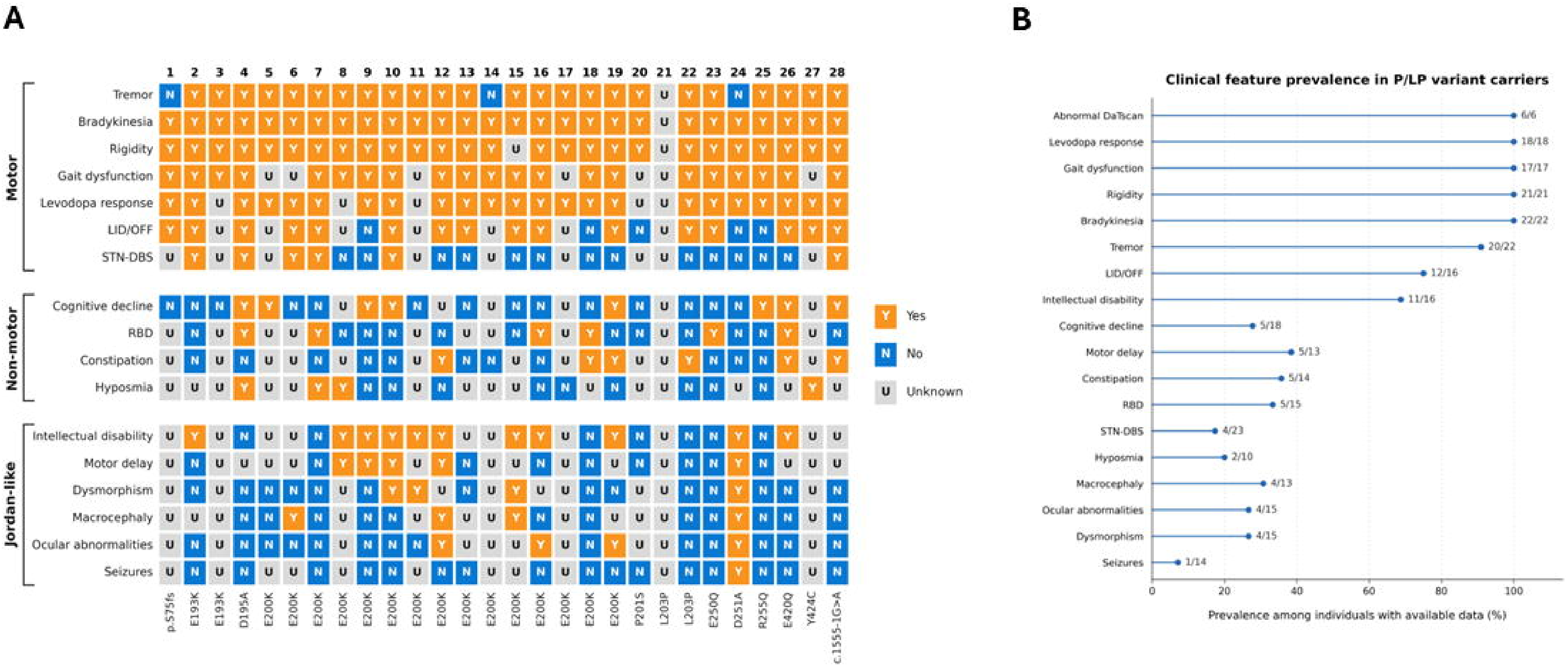
Clinical phenotype of *PPP2R5D* variant carriers. Panel **A** shows the distribution of motor, non-motor, and JS features at the individual level. Each column represents one individual, ordered by variant position along the protein sequence. Orange indicates presence, blue absence, and grey unknown/unavailable data. **Panel B** represents clinical feature prevalence among carriers of *PPP2R5D* P/LP variants. Overall, the figure shows a predominantly motor, levodopa-responsive parkinsonian phenotype, with neurodevelopmental and non-motor features present in a subset of cases.

Overall, at least one clinical feature of Jordan syndrome was reported in 12 of 16 individuals (75.0%; 95% CI, 47.6% to 92.7%) with definitive neurodevelopmental status (any documented feature present versus all five assessed features absent), or 12 of 19 individuals (63.2%; 95% CI, 38.4% to 83.7%) with at least one neurodevelopmental feature assessed. Intellectual disability was reported in more than half of those with available data (11 of 16, 68.8%). The spectrum of intellectual disability ranged from mild to severe, including nonverbal presentation. Motor delay was reported in 5 of 13 individuals with available data (38.5%). Macrocephaly was reported in 4 of 13 (30.8%), while dysmorphic features (low-set ears) and ocular abnormalities (hypometric saccades; fragmented saccades; supranuclear gaze palsy; hyperopia and presbyopia) were each reported in 4 of 15 individuals with available data (26.7%). Seizures were reported in 1 of 14 individuals with available data (7.1%). Although median age at onset of parkinsonism was lower among individuals with intellectual disability than among those without intellectual disability (36.0 years [IQR, 30.0 to 40.0; range, 28 to 52; n = 11] versus 49.0 years [IQR, 34.0 to 61.0; range, 26 to 63; n = 5]), this comparison was underpowered and did not reach statistical significance (Mann-Whitney U test, p = 0.31; Hodges-Lehmann median difference, -11.0 years [95% CI, -27.0 to 5.0 years]).

A positive family history of parkinsonism was present in 6 of 23 P/LP carriers (26.1%; 95% CI, 10.2–48.4). Within the GP2 cohort, 921 of 8,888 controls with explicit Yes/No responses reported a positive family history (10.4%; 95% CI, 9.7–11.0); 6,424 controls were “Not reported”. P/LP carriers were more likely to report a positive family history (Fisher’s exact p = 0.027; OR = 3.05; 95% CI, 0.98–8.14). A positive family history of intellectual disability/developmental disorders was reported in 3 of 15 P/LP carriers (20.0%; 95% CI, 4.3–48.1), but no equivalent control variable was available for comparison.

Motor parkinsonian features included bradykinesia in 22/22 individuals with available data (100.0%), rigidity in 21/21 (100.0%), gait dysfunction in 17/17 (100.0%), tremor in 20/22 (90.9%), and levodopa responsiveness in 18/18 (100.0%).

Motor complications, including levodopa-induced dyskinesias and/or OFF fluctuations, were reported in 12/16 individuals (75.0%) with available data. Among the six individuals with available FP-CIT SPECT/DaTscan results, all had abnormal findings (6/6, 100.0%), consistent with presynaptic nigrostriatal dopaminergic degeneration. Subthalamic nucleus (STN)-DBS was performed in four individuals (17.4%), with clinical benefit reported in all three individuals with documented outcomes, including one with an exceptional response characterized by complete discontinuation of levodopa and resolution of severe levodopa-induced dyskinesias 10 years after surgery. Outcome data were unavailable for the remaining individual.

Classic nonmotor features of PD were documented in a subset of individuals, although ascertainment was incomplete. Adult-onset cognitive decline was reported in 5/18 (27.8%), rapid eye movement sleep behavior disorder in 5/15 (33.3%), constipation in 5/14 (35.7%), hyposmia in 2/10 (20.0%), and orthostatic symptoms in 3/14 (21.4%) individuals with available data.

Among the remaining five individuals carrying high-priority VUS and LoF variants, three had early-onset parkinsonism (age at onset under 50 years; median, 43.0 years; IQR, 34.0 to 50.0; range, 32 to 73 years), all five showed levodopa responsiveness, and adult-onset cognitive decline was reported in three of four individuals with available data. No JS-associated neurodevelopmental features were documented.

Including carriers of P/LP, high-priority VUS and LoF variants, seven ancestries were represented in our study, in addition to individuals with unknown ancestry (**Figure 1, Panel C**). European ancestry accounted for 13 of 28 variant carriers (46.4%), followed by African ancestry (5/28, 17.9%). East Asian ancestry and individuals of unknown ancestry each represented 3 of 28 carriers (10.7%). The remaining carriers were of Middle Eastern, Central Asian, Ashkenazi Jewish, and African American/Caribbean ancestries (1/28, 3.6% each). **Figure 1, Panel D** shows the main demographic characteristics of the cohort.

### Literature review of clinical features of PPP2R5D-associated parkinsonism

To contextualize the clinical spectrum observed in our cohort, we reviewed the 11 independent individuals with *PPP2R5D*-associated parkinsonism previously reported in the literature [3–8,16,17] (Suppl. Table 2). The median age at onset of parkinsonism across all of these individuals was 27 years (IQR, 25-34; range, 20-40 years). Levodopa responsiveness was reported in 11/11 (100.0%) individuals, while tremor was present in 8/10 (80.0%). Intellectual disability was reported in 9/11 (81.8%) individuals, motor developmental delay in 8/10 (80.0%) individuals with available data, and dysmorphism in 4/4 (100.0%). Dopaminergic imaging was abnormal in 7/8 (87.5%) individuals with available DaTscan data. These findings were largely concordant with those observed in our cohort.

### SKAT-O

Gene-based SKAT-O analyses using RVTESTS did not identify significant associations between *PPP2R5D* variation and PD in any ancestry group across the three variant masks evaluated. No significant enrichment was observed for ultra-rare damaging exonic and splice-altering variants, ultra-rare damaging missense variants within established mutational hotspot regions, or P/LP variants, with all nominal *p*-values > 0.05.

### Fisher’s Exact Test

Out of 649,968 gnomAD individuals from the three selected ancestries, 10 (0.0015%) carrying P/LP and 20 (0.0031%) with high-priority VUS were found. In an exploratory comparison with ancestry-matched gnomAD reference populations, no significant enrichment in PD subjects was observed for ultra-rare predicted damaging exonic and splice-altering variants (minor allele frequency <0.0001 and CADD score >20). However, P/LP variants were significantly enriched among PD cases of European ancestry (odds ratio = 37.88, 95% CI 12.97–112.63, Bonferroni-corrected p = 8.16 × 10⁻¹) and East Asian ancestry (odds ratio = 19.32, 95% CI 1.91–946.30, Bonferroni-corrected p = 0.011), but not African ancestry (odds ratio = 14.18, 95% CI 0.18– 1101.58, Bonferroni-corrected p = 0.38). Similarly, damaging missense variants located specifically within established *PPP2R5D* mutational hotspot regions (including all the identified P/LP variants) were significantly enriched among PD cases of European ancestry (odds ratio = 17.65, 95% CI 7.68–38.28, Bonferroni-corrected p = 2.53 × 10⁻) and East Asian ancestry (odds ratio = 9.66, 95% CI 1.38–106.84, Bonferroni-corrected p = 0.029), but not African ancestry (odds ratio = 4.72, 95% CI 0.09 to 58.87, Bonferroni-corrected p = 0.72).

## Discussion

P/LP variants in *PPP2R5D* are associated with JS, a rare neurodevelopmental disorder. To date, early-onset parkinsonism has been described in only 11 individuals with JS, and the associated clinical and genetic spectrum remains incompletely defined [3–8,16,17].

In this study, we aimed to define the role of *PPP2R5D* in parkinsonism through a large-scale, multi-ancestry genetic and phenotypic analysis. By screening 50,304 individuals with PD, we identified seven pathogenic or likely pathogenic (P/LP) *PPP2R5D* variants in 23 unrelated patients. Together with the observed enrichment of damaging hotspot missense variants in case-control analyses, these findings support *PPP2R5D* as a rare genetic cause of parkinsonism, particularly in cases with early-onset disease.

Most pathogenic *PPP2R5D* variants reported to date are missense changes affecting three conserved regions of the protein [14]. Although more than 20 variants have been classified as P/LP for JS, only five variants (p.R91S, p.E198K, p.E200K, p.E250K, and p.D251N) had been reported in association with degenerative parkinsonism in the literature before the present study [3–5,7,8,17].

Within the evaluated large PD datasets, the most frequent variant was p.E200K, the most common known pathogenic variant in *PPP2R5D*-related disease. This variant has already been identified in six of the 11 individuals previously reported in the literature, indicating that overall this is the most common pathogenic variant found in cases with parkinsonism. Previous studies suggest that this variant may interfere with the interaction between B56δ and the scaffolding and catalytic PP2A subunits, potentially disrupting holoenzyme assembly and impairing substrate dephosphorylation, possibly through a dominant-negative mechanism [14]. Besides p.E200K, all other P/LP variants identified, p.E193K, p.P201S, p.L203P, p.E250Q, p.D251A, and p.E420Q, have not been previously reported in the literature in association with parkinsonism. The p.E193K, p.P201S, and p.L203P variants fall within the same conserved cluster 1 acidic loop facing the PP2A C subunit, close to the previously reported parkinsonism-associated p.E200K and p.E198K variants, whereas p.E250Q and p.D251A lie within cluster 2, which also contains the p.E250K missense variant previously reported in association with a progressive early-onset parkinsonism phenotype, mostly in the presence of features of JS [4], while p.E420Q affects the same residue as the pathogenic p.E420K variant, which has been associated with JS but not previously reported in individuals with parkinsonism.

In addition to the P/LP variants, we prioritized three missense VUS and two predicted LoF variants as potentially disease-relevant: p.D195A, p.Y424C, p.R255Q, p.S75fs, and c.1555-1G>A. The three missense VUS showed high predicted deleteriousness scores and mapped within one of the three conserved hotspot regions [14], in proximity to known P/LP variants. The pathogenic relevance of LoF variants in *PPP2R5D* remains uncertain. The two prioritized LoF variants identified in cases were absent or extremely rare in gnomAD, and *PPP2R5D* exhibits a pLI score of 1, suggesting strong intolerance to LoF variation. However, *PPP2R5D*-related neurodevelopmental disorders have been predominantly associated with heterozygous missense variants, and parkinsonism has not been described in individuals carrying LoF variants. Additionally, the presence of a different predicted LoF variant in one control individual and in 85/807,162 (0.0105%) individuals in gnomAD indicates that additional genetic and functional evidence will be required to clarify the role of this variant class.

SKAT-O using GP2 internal controls did not show a consistent enrichment of rare *PPP2R5D* variants in PD cases, possibly reflecting limited statistical power for rare-variant testing at this sample size, given the extreme rarity of disease-associated variants. However, Fisher’s exact test using ancestry-matched gnomAD populations as controls identified a significant enrichment of P/LP variants and damaging missense variants within the conserved hotspot regions in European and East Asian PD cases. Because these comparisons used an external reference population and were not adjusted for covariates, they should be interpreted as exploratory rather than definitive case-control evidence. Functional characterization, together with replication in larger independent cohorts, will therefore be required to clarify the potential disease relevance of these variants.

The predominant documented clinical presentation among P/LP variant carriers was early-onset and levodopa-responsive parkinsonism. The median age at onset of parkinsonism was 38 years, ranging from 24 to 63 years, consistent with a phenotype spanning early-onset parkinsonism to later-onset, classical PD-like presentations. Nonetheless, most variant carriers developed motor symptoms before the age of 50 years (20/23, 87%), supporting *PPP2R5D* as a relevant candidate gene particularly in early-onset presentations.

The consistently reported motor phenotype, frequent motor complications, favorable levodopa response, and abnormal presynaptic dopaminergic imaging support a predominantly nigrostriatal parkinsonian syndrome. The available STN-DBS outcomes further suggest that selected individuals may respond to established advanced therapies, although these observations require confirmation in larger cohorts.

Importantly, neurodevelopmental features were not universal and were present only in a subset of individuals, although their apparent frequency may be affected by incomplete ascertainment. Intellectual disability was reported in 11/16 individuals with available data (68.8%); motor delay, dysmorphism, and macrocephaly were also observed in a subset of cases, though less frequently reported. These findings are compatible with *PPP2R5D*-associated parkinsonism occurring both in the context of a broader JS neurodevelopmental phenotype and in individuals without documented overt neurodevelopmental manifestations, as a predominantly motor, classical early-onset PD-like presentation.

This phenotypic variability parallels observations in other monogenic disorders, including *RAB39B*-[19], *WDR45*-[20], *EPG5*-[21], and *PSMF1*-[22] related conditions, characterized by an overlap between neurodevelopmental and neurodegenerative manifestations, with phenotypes ranging from severe childhood-onset neurological disorders to adult-onset parkinsonism. Although involved in distinct cellular pathways, these genes, together with *PPP2R5D*, highlight an emerging spectrum of genetic disorders in which neurodevelopmental abnormalities and neurodegeneration may coexist or manifest independently.

From a biological perspective, these findings emphasize the critical importance of further investigating PP2A-related pathways mechanistically in dopaminergic signaling as well as neurodevelopment [23]. PP2A is a major neuronal serine/threonine phosphatase involved in the regulation of tau phosphorylation, α-synuclein biology, synaptic signaling, and neuronal survival. Experimental studies suggest that pathogenic *PPP2R5D* variants disrupt neuronal development and intracellular signaling pathways, while broader PP2A literature implicates PP2A dysfunction in tauopathies and synucleinopathies [23]. Together, these observations support a model in which altered PP2A-mediated dephosphorylation increases susceptibility to nigrostriatal neurodegeneration, although direct neuropathological evidence is currently lacking. Biallelic variants in *PTPA*, which is involved in PP2A activation, have been linked to early-onset parkinsonism with intellectual disability [23], providing a more direct link to PP2A-related mechanisms.

This study has some limitations. Despite screening a large international PD cohort, the rarity of pathogenic *PPP2R5D* variants resulted in a relatively small number of variant carriers, limiting statistical power and the ability to assess penetrance or genotype-phenotype correlations. Furthermore, although our study included participants across multiple ancestries, the overall cohort was predominantly of European descent, which limited statistical power in non-European populations and may restrict the generalizability of our carrier frequency estimates to underrepresented ancestries. In addition, segregation analyses and confirmation of whether the variants were *de novo* were unavailable for most individuals. Clinical data were partly retrospective and not uniformly available across participants, particularly for developmental and non-motor features. Furthermore, ascertainment bias is likely, as individuals recruited through PD cohorts may have under-recognized neurodevelopmental manifestations. Finally, functional validation was not performed for prioritized VUS, and biomarker or neuropathological data were unavailable, limiting our ability to determine the pathogenicity of uncertain variants and to establish whether *PPP2R5D*-related parkinsonism represents an underlying synucleinopathy.

Overall, our findings support an association between rare *PPP2R5D* variation and an early-onset, levodopa-responsive parkinsonian phenotype that is not always accompanied by overt neurodevelopmental features. P/LP *PPP2R5D* variants were identified in 23 of 50,304 individuals with PD (0.046%), highlighting the rarity of this genetic cause of parkinsonism. However, the frequency was substantially higher among individuals with early-onset PD (0.205%) vs. late-onset PD (0.0074%). Although these frequencies remain low in absolute terms, the approximately 28-fold enrichment in early-onset compared with late-onset PD supports consideration of *PPP2R5D* in the genetic evaluation of early-onset parkinsonism. Furthermore, because parkinsonism can develop later in life, patients with JS need to be carefully monitored for parkinsonian features. It currently remains unknown whether these patients have underlying synucleinopathy. The recurrent identification of P/LP variants in cases, together with the consistent motor phenotype, and the biological relevance of PP2A-related pathways, provide converging evidence for considering *PPP2R5D* in the genetic evaluation of parkinsonism, including isolated forms, especially early-onset. The additional identification of high-priority VUS and predicted LoF variants expands the spectrum of candidate *PPP2R5D* variation potentially associated with parkinsonism, although their pathogenic relevance requires further genetic and functional validation.

By assembling a large multi-cohort series of individuals with parkinsonism carrying selected *PPP2R5D* variants, our study substantially expands the genetic and phenotypic spectrum of *PPP2R5D*-associated parkinsonism and supports further investigation of *PPP2R5D* in the context of parkinsonism.

## Data Availability

Data used in the preparation of this article were obtained from the Global Parkinson’s Genetics Program (GP2; https://gp2.org). Specifically, we used Tier 2 data from GP2 release 12 (https://doi.org/10.5281/zenodo.20932193). GP2 data can be requested through AMP PD (https://amp-pd.org). To access data of the other datasets (PD GENEration, Paris Brain Institute), please e-mail the corresponding author.

## Code Availability

All SKAT-O test code used for this article is available on GitHub https://github.com/GP2code/GP2-PPP2R5D-PD and was given a persistent identifier via Zenodo 10.5281/zenodo.24841567. Variant pathogenicity classification was performed according to ACMG/AMP guidelines using Franklin (https://franklin.genoox.com/clinical-db/home; RRID:SCR_024547). Gene-based SKAT-O analyses were conducted using RVTESTS (https://zhanxw.github.io/rvtests/; RRID:SCR_007639). Variant lollipop plots and three-dimensional protein visualizations were generated using ProteinPaint (https://proteinpaint.stjude.org/) and the PyMOL Molecular Graphics System (Version 3.0.0; https://pymol.org/; RRID:SCR_000305), respectively.

## Acknowledgments

This project was supported as part of the Global Parkinson’s Genetics Program (GP2) (https://gp2.org), a research program of Aligning Science Across Parkinson’s (ASAP) (https://ror.org/03zj4c476). ASAP is managed by the Coalition for Aligning Science (CAS) (https://ror.org/00rf4ez40). The Michael J. Fox Foundation for Parkinson’s Research (MJFF) (https://ror.org/03arq3225) is the funding and strategic partner. For a complete list of GP2 members see https://doi.org/10.5281/zenodo.7904831.

## Authors’ Roles

Study conception and design, data analysis, interpretation of data, and drafting/revision of the manuscript: Ignacio J. Keller Sarmiento, Roberta Bovenzi, Guillaume Cogan, Valentina Quintana Peña, Allison Dilliott and Niccolò E. Mencacci.

Patient ascertainment, clinical and/or genetic data collection, and patient submission: Ignacio J. Keller Sarmiento, Guillaume Cogan, Roy N. Alcalay, Azlina Ahmad-Annuar, Alexander Balck, Peter Bauer, Christian Beetz, Gulcin Benbir Senel, Traki Benhassine, Miguel Martín Bórnez, Maria Bozi, Bernabe I. Bustos, Mario Ezquerra, Agata Gajos, Kamalini Ghosh Galvelis, María del Pilar Gómez Garre, Aysegul Gunduz, Steven Gunzler, Peter Heutink, Han-Joon Kim, Walaa A. Kamel, Teresa Kleinz, Erika Lam, Lara M. Lange, Shen-Yang Lim, Natalia López González del Rey, Sarah Meftahi, Aurélie Méneret, Pablo Mir, Huw R. Morris, Henry Moore, Laura Muñoz Delgado, Martha Nance, Njideka Okubadejo, Hicham El Otmani, Nikolaos Papagiannakis, Mandy Radefeldt, Jessika Rider, Miriam Sklerov, Ai Huey Tan, Yi Wen Tay, Christelle Tesson, Claudia M. Testa, Bayasgalan Tserensodnom, Khosbayar Tulgaa, and Francesc Valldeoriola.

Study supervision, data interpretation, and critical revision of the manuscript: Cornelis Blauwendraat, Andrew B. Singleton, Christine Klein, Joanne Trinh, Alexis Brice, Niccolò E. Mencacci, and the Global Parkinson’s Genetics Program (GP2).

All authors reviewed and approved the final manuscript.

## Financial Disclosure/Conflict of Interest concerning the research related to the manuscript

CK has served as medical advisor to Centogene and Biogen and received speakers’ honoraria from Bial and royalties from Oxford University Press and Springer Nature.

